# Case report of a novel *SEPT12* missense variant impairing septin filament assembly and annulus formation in human asthenozoospermia

**DOI:** 10.64898/2026.12.10.26369913

**Authors:** Léa Morvant, Sarah Libert-Barec, Emeline Lambert, Solenne Dufour, Catherine Patrat, Lucile Ferreux, Nicolas Thierry-Mieg, Emmanuel Dulioust, F. Ray Pierre, Aminata Touré, Marjorie Whitfield

## Abstract

The annulus is a ring-like structure located at the junction between the midpiece and principal piece of the sperm flagellum. Composed of septin heteropolymers, it was show to act as a membrane diffusion barrier regulating the compartmentalization of some proteins. Here, we report the identification of a novel homozygous missense variant (p.Thr68Met) in SEPT12, in an asthenozoospermic patient exhibiting an extreme phenotype of multiple morphological abnormalities of the sperm flagella (MMAF). Detailed phenotypic characterization of patient’s spermatozoa revealed the absence of SEPT12, severe structural abnormalities of the flagellum in the annulus region, and the absence of both the annulus and SEPT4, one of its major components. Furthermore, in vitro expression of the mutated SEPT12T68M protein in HEK293T transfected cells revealed impaired septin polymerization, providing mechanistic insights into the deleterious impact of the variant. Collectively, our findings expand the phenotypic spectrum associated with SEPT12 variants and highlight the association between annulus defects and severe MMAF phenotype, two sperm abnormalities, which so far were described independently. This study provides novel insights into the contribution of septins and the annulus to sperm flagellar organization and highlights the relevance of assessing annulus integrity to refine the phenotypic characterization and diagnosis of human asthenozoospermia.

## INTRODUCTION

The sperm flagellum is a complex structure, whose formation during spermiogenesis requires the coordinated activity of numerous proteins. The axoneme, which extends along the entire flagellum, consists of nine peripheral microtubule doublets arranged around a central pair. As a major structural component of the flagellum, acting as a scaffold for motor dynein protein complexes orchestrating flagellar beating, the axoneme has been extensively studied in various species, and mutations affecting its components are now well-established to be associated with male infertility^1,2^. In addition to the axoneme, several other flagellar structures are essential, including the annulus, an electron-dense ring surrounding the axoneme at the junction between the midpiece and principal piece. During spermiogenesis, the annulus is initially located near the sperm head, and progressively migrates along the axoneme until it reaches its final position at the midpiece-principal junction where it contributes to the establishment of a membrane diffusion barrier. Indeed, the annulus was shown to control restricted distribution of the protein Basigin to specific flagellar compartments, and according to sperm maturation status^3^. Although the precise composition of the annulus is not yet fully understood, it is known to contain a core of septin polymers and associated proteins, including SLC26A8 for example, and some of them on a transitory basis (DNAJB13, sAC…)^4^. Septins are cytoskeletal GTP-binding proteins that assemble into hetero-oligomeric complexes, generally hexamers or octamers, through interactions involving their GTP-binding domains and their N- and C-terminal regions (NC interface). These complexes can further polymerize into filaments and higher-order structures^5,6^. At the sperm annulus, septins have been proposed to assemble into octamers with the following arrangement SEPT12–7–6–2–2–6–7–12 or SEPT12–7–6–4–4–6–7–12^7^. SEPT12 occupies both ends of these complexes and can connect adjacent octamers through its NC interfaces, thereby promoting filament formation. SEPT12 is also specifically expressed in the testis. Several *SEPT12* variants have been associated with male infertility, most often in the heterozygous state. Many affect the GTPase domain, which contributes to nucleotide binding and/or hydrolysis. Examples include T89M in a patient with asthenoteratozoospermia^8^, D197N in patients with oligoasthenozoospermia^7,8^, and T96I in patients with asthenozoospermia or teratozoospermia^9^. The reported phenotypes vary in severity, and some studies have directly demonstrated an impact on annulus presence or integrity.

Mouse models have provided further insight into the role of SEPT12 in male fertility. In particular, knock-in models developed in recent years have demonstrated that the polymerization capacity of SEPT12 is essential for septin filament assembly and, consequently, annulus formation. Mice carrying the D197N^7^ or S196E^10,11^ variants are infertile and display characteristic flagellar bending, sometimes forming a hairpin-like configuration, together with annulus defects. In these models, the mutated SEPT12 proteins are unable to support septin interactions required for octamer and filament assembly. Similar annulus-associated flagellar bending was also reported in other mouse models with annulus defects, including *Sept4*- and *Slc26a8*-deficient mice; these models frequently display midpiece abnormalities as well^12–14^.

Asthenozoospermia, characterised by reduced or absent sperm motility, can result from structural and/or functional defects of the sperm flagellum. Among its structural causes, multiple morphological abnormalities of the sperm flagella (MMAF) is a severe phenotype characterised by a combination of absent, short, coiled, bent or irregular flagella ^15,16^. In the present study, we identified a novel homozygous *SEPT12* missense variant in an infertile man presenting with asthenoteratozoospermia and severe sperm flagellar abnormalities consistent with an MMAF phenotype To our knowledge, this is the first report linking a *SEPT12* variant to an MMAF phenotype. The patient carrying the homozygous *SEPT12* c.203C>T (p.Thr68Met) variant displayed marked flagellar abnormalities, including annulus disruption, midpiece disorganisation, midpiece–principal piece disjunction and a distinctive pattern of flagellar angulation at the junction. Furthermore, using a cell-based expression model, we show that the T68M substitution impairs the ability of SEPT12 to form filament-like structures.

## RESULTS

### A novel missense variant in *SEPT12*

The patient was evaluated for primary infertility at a reproductive biology department in France. No other clinical abnormalities were reported. Semen analysis revealed severely impaired sperm motility with 5% total motility and no progressive motility, whereas sperm concentration was normal, and vitality was nearly normal (**Table 1**). Sperm morphology assessment showed severe teratozoospermia, with only 2% of morphologically-typical spermatozoa and a high proportion of short flagella, consistent with an MMAF phenotype (**Figure 1**).

**Table 1.** Semen characteristics of individual with identified *SEPT12* mutation.

|  | Semen Characteristics |  |  |  |  |  | Midpiece Abnormalities (%) |  |  | Flagellar Abnormalities (%) |  |  |  |  |  |
|  | pH | Volume (ml) | Total sperm count (10<sup>6</sup>) | Total motility (%) | Progressive motility (%) | Vitality (%) | Bent tail | Abnormal residual cytoplasm | Thin Midpiece | Absent | Short | Irregular Caliber | Coiled | Multiple | Typical forms |
|---|---|---|---|---|---|---|---|---|---|---|---|---|---|---|---|
| Patient | 7.9 | 2.1 | 49.77 | 5 | 0 | 53* | 15* | 7* | 3* | 3 | 31* | 1 | 7 | 0 | 2* |
| Reference limits | 7.2 | 1.5 | 39 | 40 | 32 | 58 | 13 | 4 | 0 | 5 | 1 | 2 | 17 | 1 | 23 |

Lower reference limits for semen analysis are provided according to the World Health Organization (WHO) standards and the distribution range of morphologically normal spermatozoa observed in 926 fertile individuals (Auger 2016). \* Indicates abnormal values.

**Figure 1.**
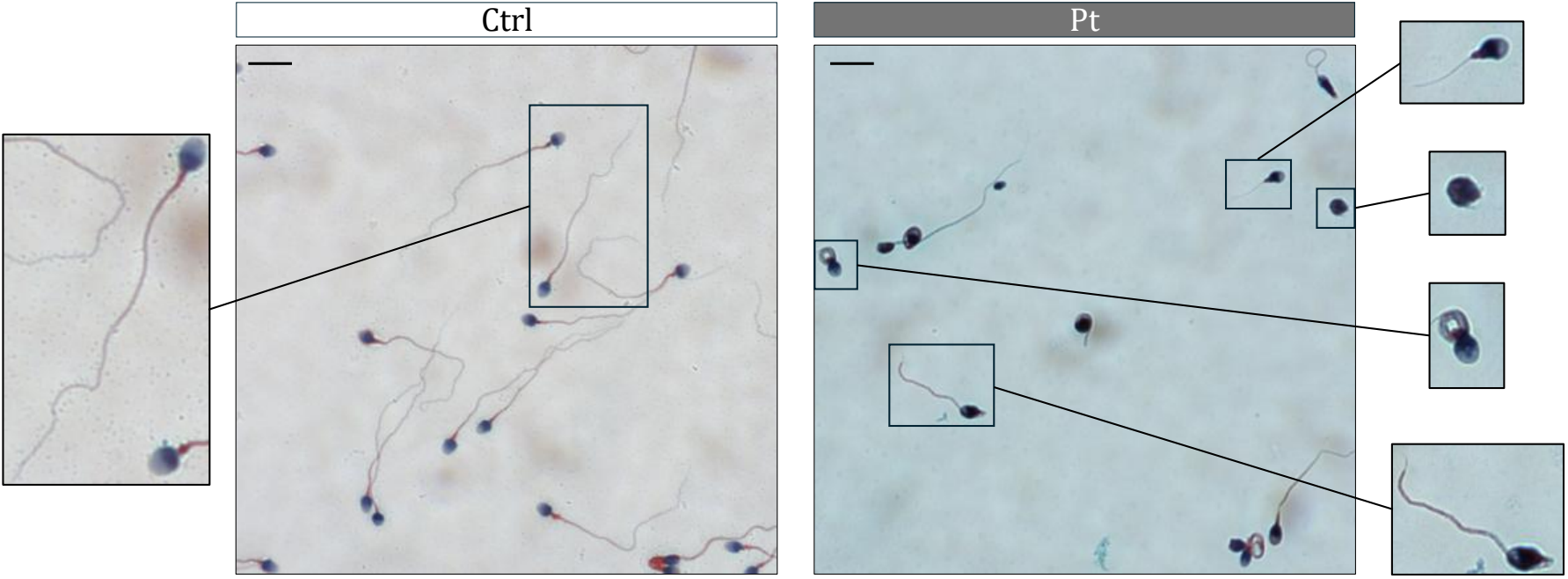
Sperm morphology in the control and SEPT12 patient. Representative light microscopy images of spermatozoa stained by Shorr from a control individual (Ctrl) and the patient (Pt). The severe flagellar abnormalities (MMAF phenotype) observed in the patient are illustrated, including short, absent, coiled and irregular flagella. Scale bar 10 μm.

Whole-exome sequencing (WES) was performed to identify a potential genetic cause of the patient’s phenotype. Following data processing and filtering, the homozygous *c*.*203C>T* variant in *SEPT12* was identified (**Supplementary Figure 1**). *SEPT12* comprises 10 exons, nine of which are coding. The *c*.*203C>T* variant is located in exon 3 (**Figure 2A**) and results in the amino acid substitution p.Thr68Met within the GTPase domain, immediately downstream of the G1 box (**Figure 2B**). Although no post-translational modification has been reported or predicted for the residue Thr68, it is highly conserved across species (**Figure 2C**). The *c*.*203C>T SEPT12* variant has a very low allele frequency in gnomAD (3.99.10^−6^) and was predicted to be probably damaging by PolyPhen-2 and deleterious by SIFT. Taken together, these findings support a potential contribution of this variant to the patient’s sperm phenotype.

**Figure 2.**
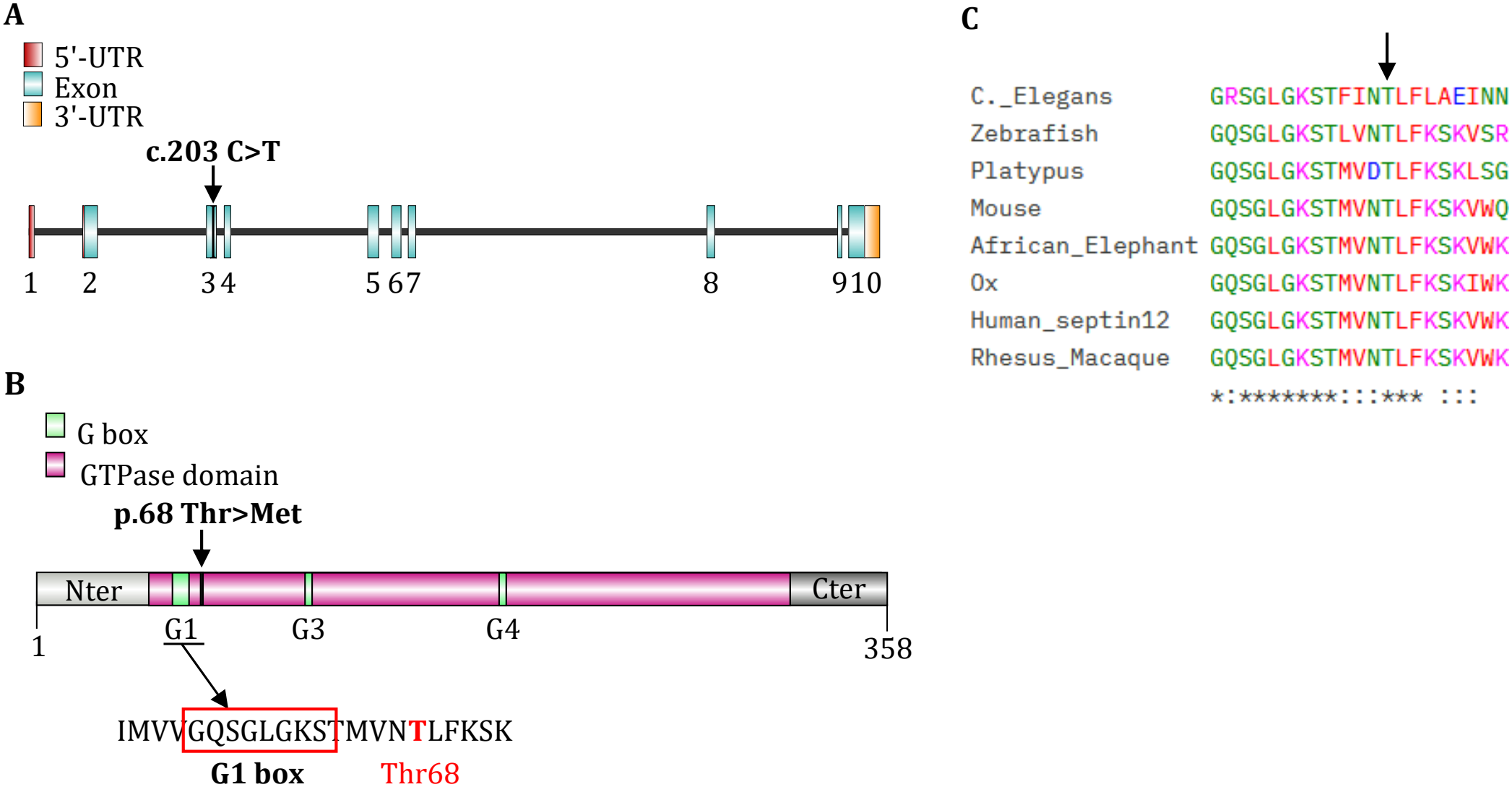
Identification and conservation of the *SEPT12* variant. (**A**) Schematic representation of the *SEPT12* gene with exons (boxes) and introns (line) showing the location of the *c*.*203C>T* variant in exon 3. (**B**) Schematic representation of SEPT12 protein and its GTPase domain. The position of the residue Thr68 immediately downstream the G1 box is indicated. (**C**) Multiple sequence alignment showing evolutionary conservation of the Thr68 residue across the indicated species.

### Molecular consequences of the *SEPT12* variant

To investigate the molecular consequences of the *SEPT12* variant, RT-PCR analyses were performed using sperm samples from the patient and a control individual. Primers were designed to span the exon 1/2 and exon 3/4 boundaries. An amplicon of the expected size (413 bp) was detected in both the control and patient samples (**Figure 3A**). Normalization to the housekeeping gene, *HPRT*, indicated a slight decrease in *SEPT12* transcript abundance in the patient, which appeared negligible. These results suggest that the missense variant does not substantially affect *SEPT12* transcript abundance.

**Figure 3.**
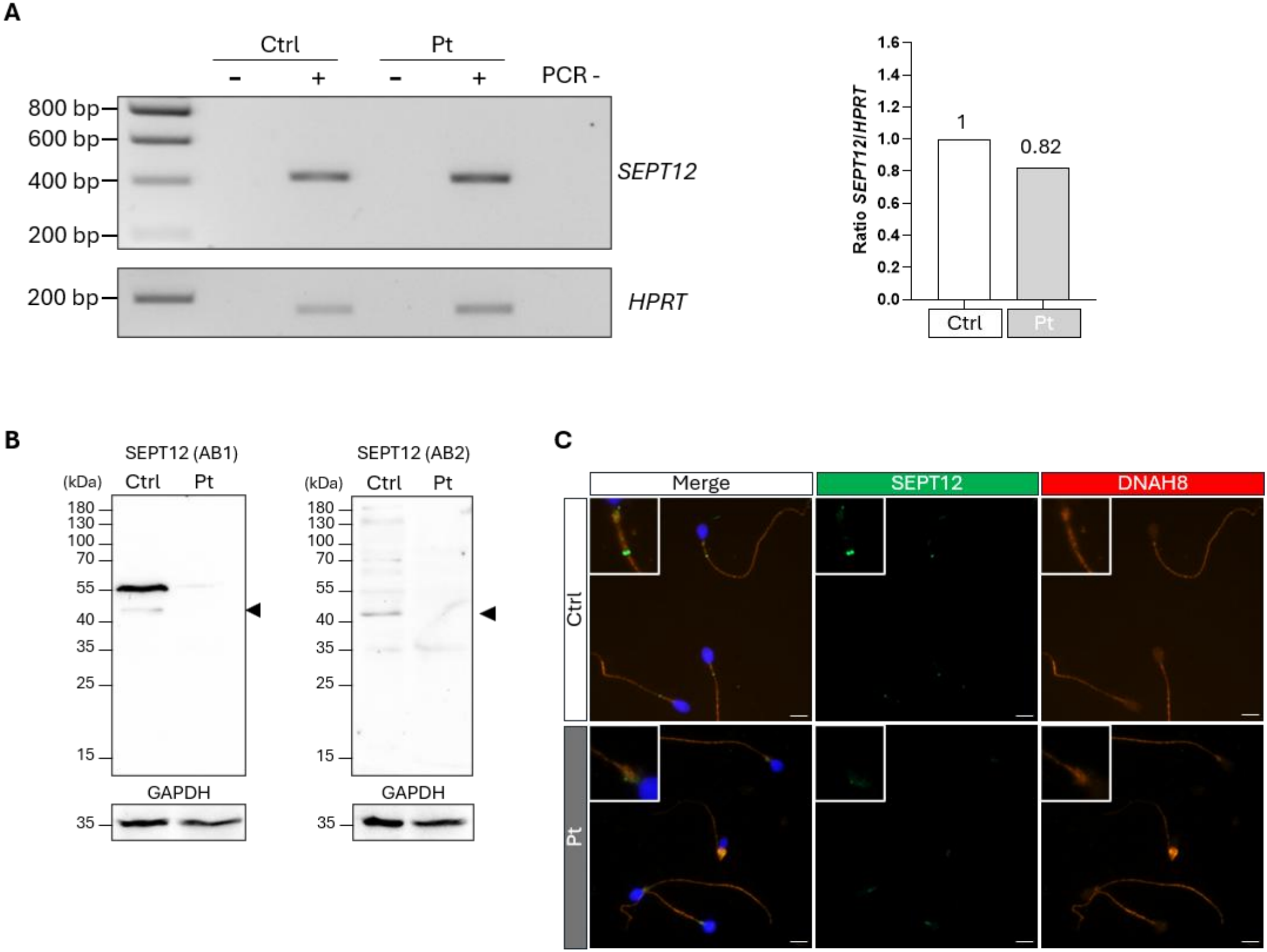
*SEPT12* transcript and protein analyses in spermatozoa from the control and patient. **(A)** RT-PCR analysis of *SEPT12* transcripts in control (Ctrl) and patient (Pt) sperm samples. *HPRT* was used for normalization, and experimental negative controls are indicated. The expected 413-bp *SEPT12* amplicon is detected in both samples. **(B)** Western blot analysis of sperm protein extracts using two anti-SEPT12 antibodies (AB1: Invitrogen, and AB2: Biotechne) and GAPDH as a loading control. The ∼40-kDa SEPT12 expected band detected in the control by both antibodies (AB1 and AB2) is not detected in the patient. An additional ∼55-kDa band is detected by AB1 in the control and is also markedly reduced in the patient. **(C)** Representative immunofluorescence images showing SEPT12 (green) and DNAH8 (red) staining in control and patient spermatozoa; DAPI labels nuclei (blue). The annular SEPT12 signal is not detected in the patient. The inset shows a magnified view. Scale bar 5μm.

SEPT12 protein levels were then assessed by Western blotting using sperm protein extracts from the patient and a control individual, and GAPDH as a loading control. We used two different antibodies, directed against SEPT12, AB1 and AB2, which both detected a band consistent with the expected molecular mass of SEPT12 (∼40 kDa) in the control sample. Importantly, this band was not detected in the patient’s sample, indicating the absence of SEPT12 in the patient (**Figure 3B**). Notably, antibody (AB1) also detected a prominent band at approximately 55 kDa in control sample, which was also almost undetectable in the patient. Such a higher band associated with SEPT12 protein was previously reported^17^, raising the possibility of a modified form of SEPT12; however, its molecular identity remains to be established.

SEPT12 localization was next examined by immunofluorescence on sperm smears. Co-staining with DNAH8, a component of axonemal outer dynein arms, was used to visualize the flagellum, when present in patient sperm. In control spermatozoa, SEPT12 displayed the characteristic annular dot-like signal at a position consistent with the end of the midpiece. This signal was not detected in the patient’s spermatozoa (**Figure 3C**). Taken together, these findings indicate that *SEPT12* transcript is retained, whereas SEPT12 protein is not detectable as a ring-shaped signal in patient’s spermatozoa.

### Effects of the variant on the annulus and flagellar phenotype

Transmission electron microscopy (TEM) was performed to examine sperm ultrastructure. In control spermatozoa, an electron-dense structure was visible at the junction between the two flagellar compartments, whereas this structure was not observed in patient’s spermatozoa, consistent with the absence of the annulus (**Figure 4A, asterisk**). TEM also revealed a markedly disorganized midpiece in patient’s sperm, with abnormally shaped and irregularly distributed mitochondria. In addition, the midpiece and principal piece appeared disconnected, with an axonemal region lacking both mitochondria and fibrous sheath (**Figure 4A, arrowhead**). To further assess annulus integrity, SEPT4 immunofluorescence was performed. The characteristic annular signal was readily detected in control spermatozoa but was not detected in the patient (**Figure 4B**), supporting annulus disruption. Midpiece abnormalities were also examined by immunofluorescence using COX4 and AKAP4 to label the mitochondrial sheath and fibrous sheath of the principal piece, respectively. In control spermatozoa, the midpiece displayed a regular morphology and was continuous with the principal piece. In the patient, the COX4-positive midpiece appeared shortened and thickened, with occasional mislocalization of mitochondria (**Figure 4C, asterisk**). The two flagellar compartments also appeared clearly disconnected (**Figure 4C, arrowhead**).

**Figure 4.**
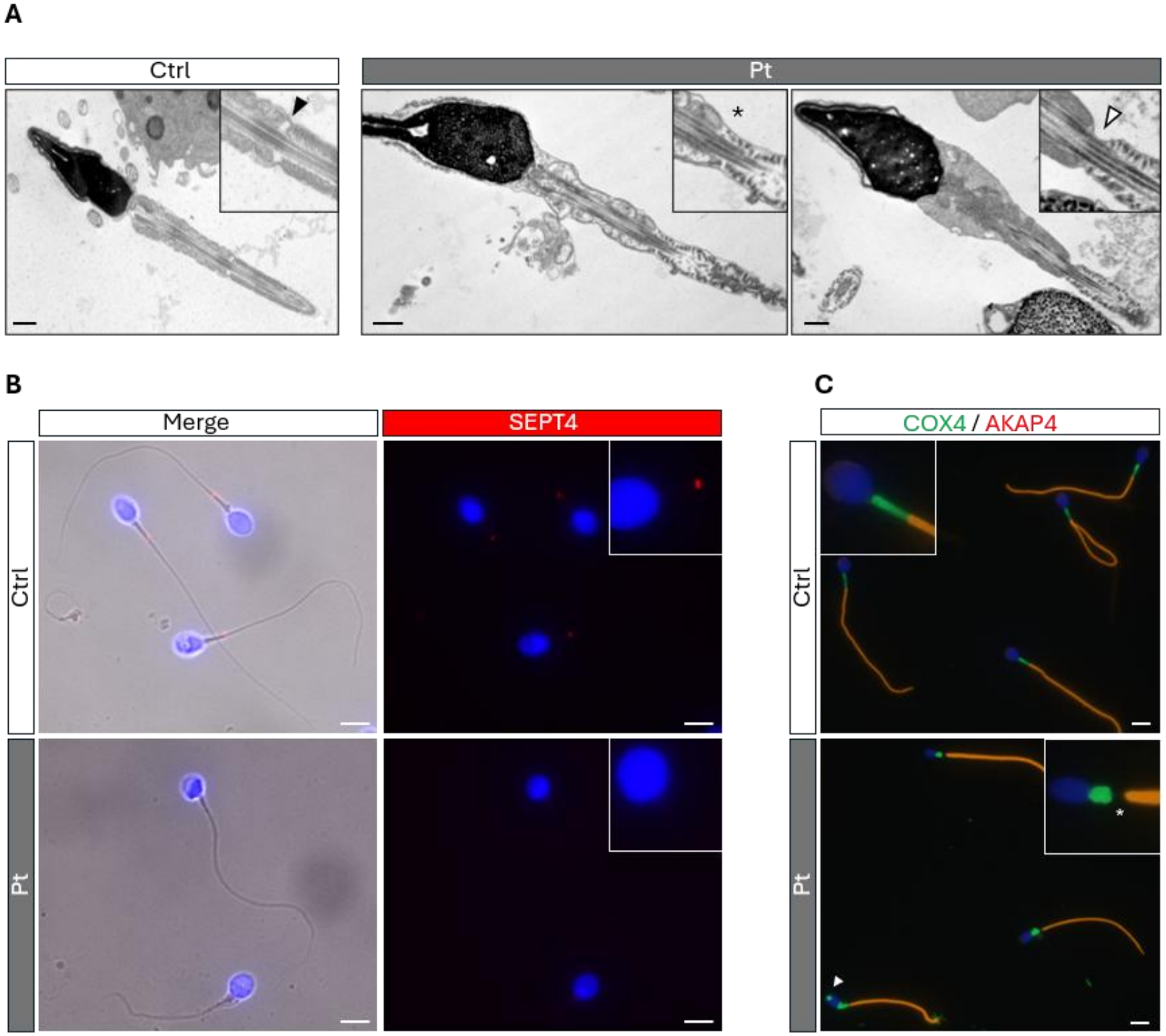
Annulus disruption and flagellar structural abnormalities in the SEPT12 patient. **(A)** Representative TEM images of control and patient spermatozoa showing the annulus at the midpiece–principal piece junction in the control (black arrowhead) and its absence in the patient (asterisk). Midpiece disorganization and an uncovered axonemal region at the junction (white arrowhead) are also observed in the patient. Scale bar 0.5μm. **(B)** SEPT4 immunofluorescence (red) in control and patient spermatozoa showing the annular signal in the control and its absence in the patient. Merged image showing SEPT4 immunofluorescence and brightfield. Scale bar 5μm. **(C)** COX4 (midpiece/mitochondrial sheath - green) and AKAP4 (principal-piece fibrous sheath - red) immunofluorescence showing a shortened and disorganized midpiece and midpiece–principal piece disjunction in the patient. DAPI labels nuclei (blue). Scale bar 5μm. The inset shows a magnified view.

Midpiece–principal piece disjunction has been reported in human and mouse models carrying mutations that affect annulus components^8,10,13^. In mice, flagellar bending specifically at the junction, sometimes reaching a hairpin-like configuration, has also been described in annulus-deficient models^12,14^. We therefore investigated whether this phenotype could also be observed in patients with annulus defects. The proportion of spermatozoa displaying this type of flagellar bending was assessed in sperm from control individual and SEPT12 patient (**Figure 5**). A second MMAF patient carrying a previously reported mutation in *AK7*^18^, which encodes an axonemal protein and not an annulus component, was included to rule out a general association of flagellar bending to MMAF phenotype. The analysis revealed a marked increase in this phenotype in the SEPT12 patient as compared with both the control individual and the AK7 patient. Thus, as reported in mouse models, annulus defects in humans may be associated with characteristic flagellar bending at the midpiece–principal piece junction, sometimes reaching a hairpin-like configuration.

**Figure 5.**
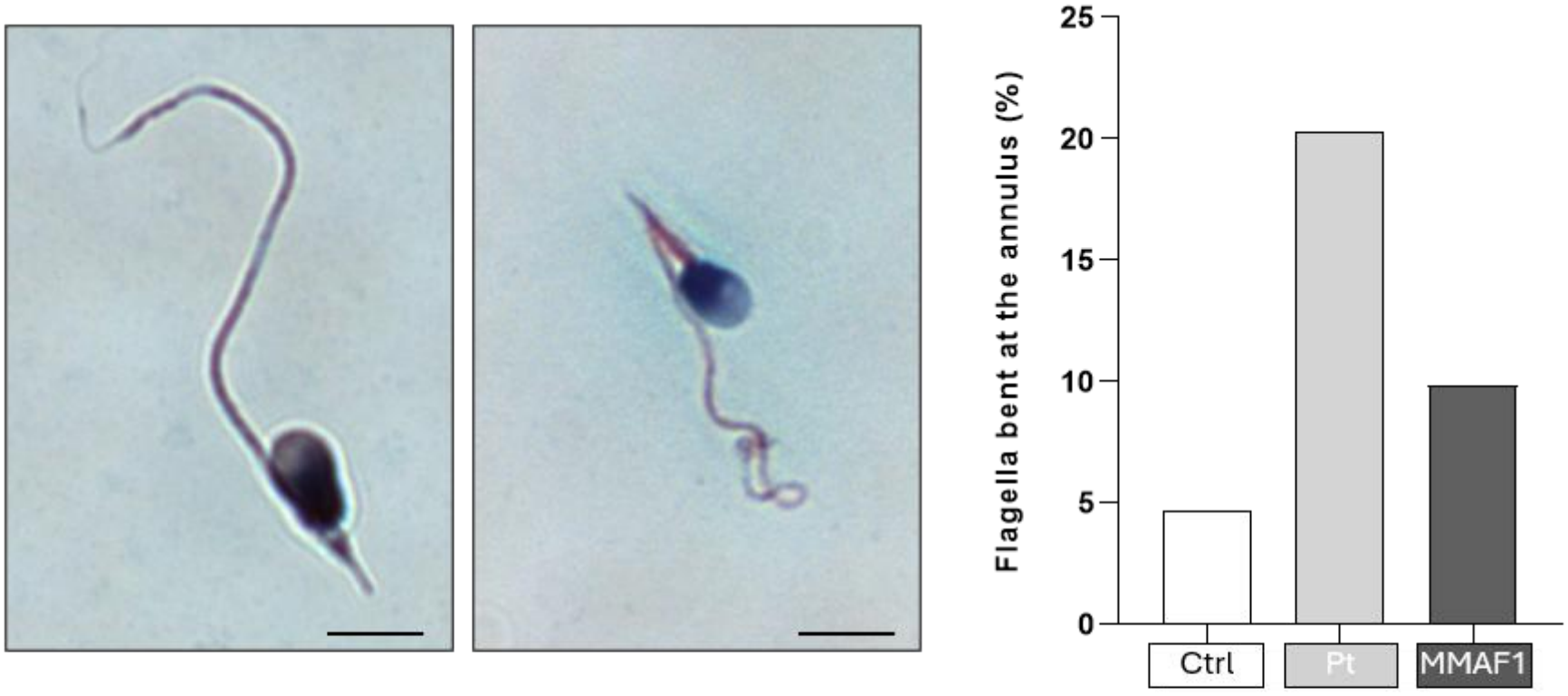
Quantification of flagellar bending at the midpiece–principal piece junction. Histogram of the percentage of spermatozoa displaying flagellar angulation/bending at the midpiece–principal piece junction in a control individual (Ctrl), the *SEPT12* patient (Pt) and an MMAF patient carrying an *AK7* variant (MMAF1). At least 300 spermatozoa were counted for each individual. The analysis indicates an increased frequency of flagellar angulation in the *Pt* compared with the control and the MMAF1 patient. Scale bar 5μm.

### Effect of the variant on SEPT12 filament-forming capacity

Septins can form filament-like structures when expressed in cultured cells. To determine whether the identified *SEPT12* (c.203C>T; p.Thr68Met) variant affects SEPT12 property, we performed transient transfection in HEK293T cells to produce the mutated protein and assess its polymerization properties as compared to the wild-type protein. The c.203C>T mutation was introduced by site-directed mutagenesis into a FLAG-SEPT12 expression plasmid, and both plasmids were comparatively evaluated (**Figure 6**). Following anti-FLAG immunofluorescence, wild-type SEPT12 was observed in filament-like cytoplasmic structures. In contrast, the SEPT12^T68M^ mutant protein displayed a punctate distribution and formed aggregates, with no comparable filament-like structures being detected. These observations indicate that the T68M substitution impairs the formation of SEPT12 filament-like structures in this cell-based model.

**Figure 6.**
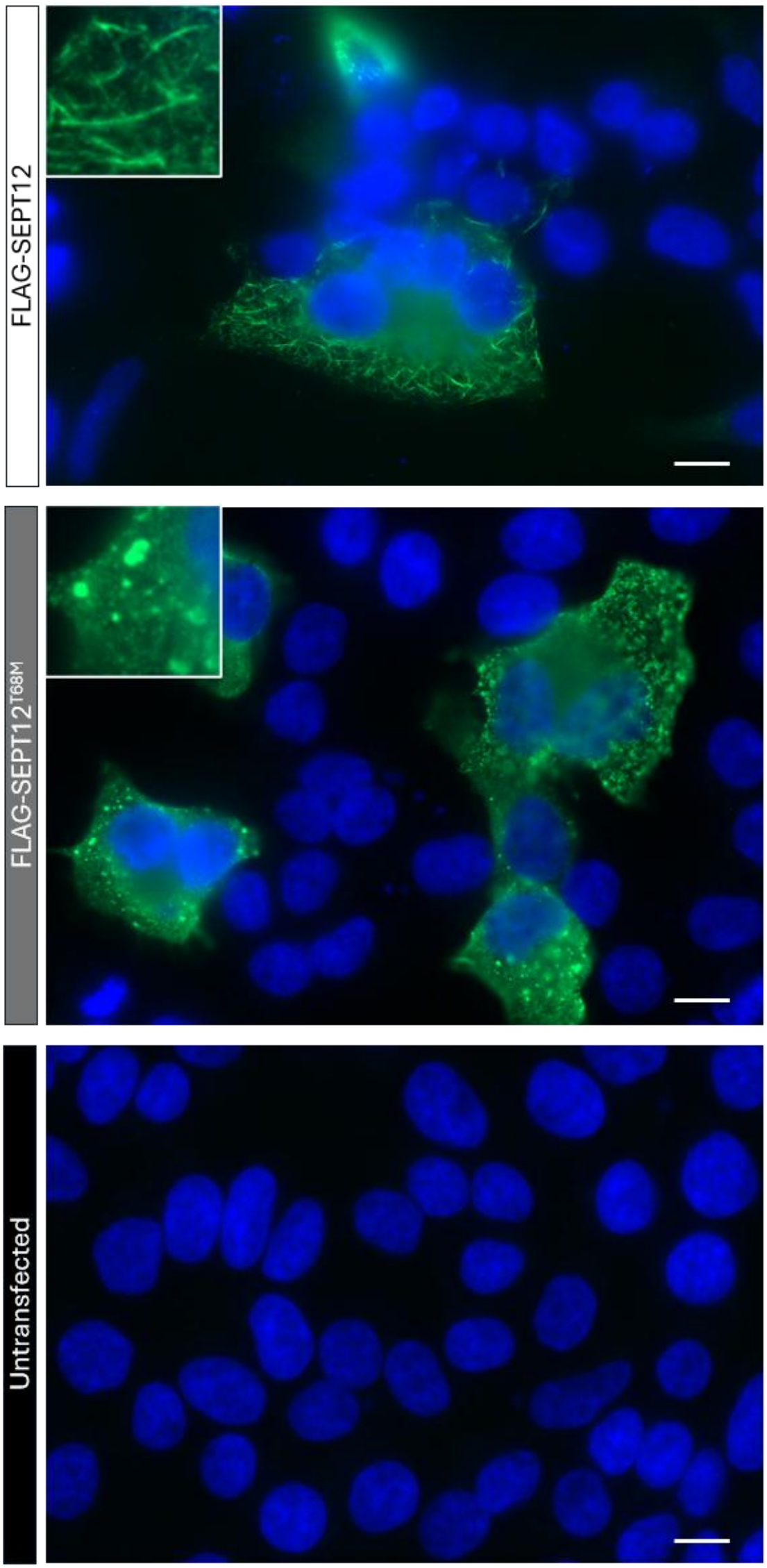
SEPT12 T68M impairs the formation of filament-like structures in HEK293T cells. Representative immunofluorescence detection of FLAG-tagged SEPT12 proteins (green) after transient transfection in HEK293T cells: FLAG-SEPT12 (wild type) or FLAG-SEPT12^T68M^. Untransfected cells are also imaged as negative control. Wild-type SEPT12 displays filament-like cytoplasmic structures, whereas SEPT12^T68M^ shows a punctate/aggregated distribution. DAPI labels nuclei (blue). Scale bar 10μm. The inset shows a magnified view.

## DISCUSSION

Our findings show that the SEPT12 p.Thr68Met variant alters SEPT12 properties *in vitro*, particularly its ability to form filament-like structures. We also show that in ejaculated spermatozoa from the patient, the SEPT12^T68M^ protein together with SEPT4 are not present. This is associated with annulus absence and severe structural defects of the flagellum, especially midpiece disorganisation and defects at the midpiece–principal piece junction. Importantly, those annulus-related defects are observed in the context of MMAF phenotype, a severe growth defects of sperm flagella. To our knowledge, this is the first case of annulus defects reported in the MMAF context in humans^19^. This study therefore not only advances our knowledge on the genetic etiology of MMAF but also provides new insights into more precise categorization of the MAAF phenotype.

### SEPT12 p.Thr68Met variant is associated with MMAF and annulus-related defect

The T68 residue is highly conserved and is located within the GTPase domain, immediately downstream the G1 box. Several SEPT12 variants affecting the GTPase domain were previously reported. These reported variants affect different aspects of GTPase-domain function: T89M was reported to reduce GTP hydrolysis, whereas D197N affects GTP binding^7,8^. They also showed the same *in vitro* polymerization defects that we observed for the SEPT12 T68M variants. However, these variants were associated with overall milder flagellar defects than those observed in our study^7–9^. The differences in the mutated residues and impact in GTPase activity may contribute to the differences in phenotypes. Importantly, the homozygous status of the T68M variant as opposed to the heterozygous state so far reported for all *SEPT12* variant, may also contribute to the severity of the flagellar defects, resulting in the extreme MMAF phenotype.

In the patient described here, SEPT12 protein was not detected despite normal expression of the transcript as compared to control individual. One possibility is that the T68M substitution destabilizes the protein and promotes its degradation. Alternatively, impaired filament assembly may prevent the mutant protein from being integrated into septin structures, potentially altering its stability and fate during spermiogenesis. In spermatozoa, non-assembled septin polymers could also be eliminated with residual cytoplasm during spermiogenesis, although this remains speculative.

### Annulus defects are associated with midpiece disorganisation and midpiece–principal piece disjunction

In addition to annulus disruption, the patient displayed midpiece abnormalities detected by both TEM and immunofluorescence using COX4 and AKAP4. The midpiece appeared shortened and disorganized, and mitochondria displayed abnormal morphology and distribution. An association between annulus defects and midpiece abnormalities has previously been described in mouse models affecting SEPT4^13,14^ and SLC26A8^12^, as well as in patients carrying variants in *SEPT4*^17^ or *SLC26A8*^20,21^. Midpiece abnormalities have not been specifically emphasized in previous studies of *SEPT12* mutations, although closer examination of published TEM and immunofluorescence images suggests that similar defects may also be present^7,8,10^.

Another striking feature was the disjunction between the midpiece and principal piece, together with increased flagellar bending at the annulus, sometimes reaching a 180° hairpin-like configuration. Such abnormalities have been described in human and mouse models carrying SEPT12 variants^7,8^, and bending was quantified in the S196E mouse model^10^. Some studies have referred to a “thin midpiece”; however, this terminology may not accurately describe the ultrastructural defect observed here. TEM revealed an uncovered axonemal region at the midpiece–principal piece junction, lacking both mitochondria and fibrous sheath, rather than a uniformly attenuated midpiece. We therefore favor the terms “midpiece–principal piece disjunction” or “uncovered axonemal region at the midpiece–principal piece junction.” The comparison with an *AK7*-mutated MMAF patient further suggests that junctional bending may be more closely associated with annulus defects than with the MMAF phenotype per se. Nevertheless, this interpretation will require validation in larger cohorts.

Altogether, these observations suggest that the annulus may contribute to the structural organization and maintenance of the midpiece–principal piece junction, beyond its established role as a membrane diffusion barrier. Flagellar bending and disjunction may therefore represent useful microscopic signatures for annulus defects in infertile men, although their diagnostic value remains to be established.

### Perspectives

Although several *Sept12*- and *Sept4*-mutant models have demonstrated profound defects in annulus assembly and septin localization, the fate of septin subunits that fail to assemble during spermiogenesis remains poorly understood. In particular, whether these proteins are retained in spermatozoa, degraded intracellularly or eliminated with residual cytoplasm has rarely been investigated. SEPT4 remained detectable in sperm from the SEPT12 S196E mouse model despite its lack of annular localization^10^, and SEPT12 levels were maintained in sperm from patients with biallelic SEPT4 variants despite defective annular localization^17^. Further investigation of the abundance and localization of other septins in the spermatozoa of patients with annulus defects may help in clarifying the interdependence of septin subunits and the molecular consequences of their pathogenic variants.

## Conclusion

In conclusion, we identified the homozygous *SEPT12 c*.*203C>T* (p.Thr68Met) variant, which, *in vitro*, alters SEPT12 properties and impairs its ability to form filament-like structures. In sperm from the patient, this variant is associated with the absence of SEPT12 together with the absence of annulus structure, and severe flagellar abnormalities, including midpiece disorganisation, midpiece–principal piece disjunction and bending. These morphological features provide additional criteria for refining the phenotypic characterization and classification of sperm defects in asthenozoospermic men. Further studies in larger cohorts of patients will be needed to assess the prevalence and diagnostic value of annulus defects within the MMAF phenotype spectrum.

## Materials and Methods Study participants

The patient was recruited through a reproductive biology department in France as part of a research program investigating the genetic causes of male infertility. The collection and use of semen samples from patients and control individuals, together with genetic analyses, were approved by the Ile-de-France III Committee for the Protection of Persons (CPP; authorization no. SC-2748; AP-HP Cochin; E. Dulioust and A. Touré) and conducted in accordance with the Declaration of Helsinki. Written informed consent was obtained from all patients and control individuals before inclusion in the study.

### Semen samples

Semen samples were obtained by masturbation after 2–7 days of sexual abstinence. Semen analyses were performed according to the World Health Organization (WHO) criteria (World Health Organization, 2021). Sperm viability was assessed by eosin–nigrosin staining, and sperm morphology and scoring were analysed on Schorr-stained semen smears according to David’s classification and reference values established on a population of 926 fertile men^22^. Control semen samples were selected based on normal values for volume, pH, sperm concentration, motility, vitality and morphology according to WHO criteria.

### Whole-exome sequencing analysis

Whole-exome sequencing was performed on genomic DNA extracted from peripheral blood using the Oragene DNA extraction kit (DNA Genotek, Ottawa, Canada). Exome capture was carried out using the Agilent SureSelect Human All Exon V5 kit, followed by sequencing on an Illumina HiSeq 2000 platform at Genoscope (Évry, France). Sequencing data were processed using an in-house bioinformatics pipeline adapted from a previously described workflow ^23^. Briefly, reads were aligned to the GRCh38 reference genome, and single-nucleotide variants, short insertions/deletions and copy-number variations were identified using dedicated variant-calling tools. Variants were annotated and prioritized according to predicted functional impact, population frequency and potential effects on protein function or splicing. Rare variants were retained based on allele frequencies in public databases, including gnomAD. Reads supporting the *SEPT12* variant were visually inspected using Integrative Genomics Viewer (IGV). At genomic position chr16:4786069, 151 reads were available, of which 99% carried the nucleotide A instead of the reference nucleotide G. The variant was consistently detected in both forward and reverse reads, supporting a high-confidence homozygous genotype. The variant was annotated using the RefSeq reference transcript NM_144605.5 (protein accession NP_653203.2) and, because *SEPT12* is encoded on the reverse strand, corresponds to c.203C>T, resulting in the p.Thr68Met substitution.

### *In silico* analysis

Protein domains and functional regions were investigated using InterProScan. Multiple sequence alignments were performed using BLAST to identify homologous sequences, followed by ClustalW to assess evolutionary conservation of the affected amino acid residue. Gene structure and protein domain organization were illustrated using IBS2.

### Sperm smears and sperm pellets preparation

Following semen liquefaction, sperm smears were performed using 10 μL of fresh semen spread onto Superfrost Plus microscope slides (Epredia). Slides were fixed for 10 min in 4% paraformaldehyde (PFA) in PBS. After air-drying at room temperature, slides were stored at −80°C until use.

Sperm pellets were prepared from liquefied ejaculates. Spermatozoa were washed twice in PBS and centrifuged for 5 min at 500g at 4°C. Following an additional wash, samples were centrifuged for 5 min at 5000g at 4°C. The supernatant was discarded, and sperm pellets were stored at −80°C until further processing.

### RT-PCR analysis of spermatozoa

Total RNA was extracted from sperm pellets (12.5 million) using the NucleoSpin RNA kit (Macherey-Nagel), according to the manufacturer’s instructions. RNA concentration was determined using the Qubit RNA BR Assay kit (Thermo Fisher Scientific). For each sample, 130 ng of total RNA was reverse-transcribed into cDNA using the iScript Reverse Transcription Supermix for RT-qPCR (Bio-Rad, USA). A negative reverse-transcription control (RT−), lacking reverse transcriptase, was included for each sample to assess potential genomic DNA contamination. *SEPT12* transcripts were analysed by endpoint PCR (primers and expected product sizes are provided in **Table 2**) using GoTaq Flexi DNA Polymerase (Promega) and gene-specific primers designed using Primer-BLAST. HPRT was used as a reference gene for normalization. A PCR-negative control (PCR−), without template DNA, was included in each reaction.

### Western blot analysis of sperm proteins

Protein amount was analysed using sperm pellets containing approximately 5 million spermatozoa, each. Pellets were resuspended in 20 μL of 2X Laemmli sample buffer and heated at 95°C for 5 min. Samples were subsequently centrifuged at 13000g for 10 min at 4°C. β-mercaptoethanol (Merck, M3148) was added to the recovered supernatants to a final concentration of 5%, followed by a second incubation at 95°C for 5 min. Proteins were separated by SDS-PAGE using 12% acrylamide gels and transferred onto nitrocellulose membranes. Membranes were blocked in 5% milk in PBS containing 0.1% Tween-20 (PBS-T) and incubated overnight at 4°C with primary antibodies against SEPT12 (Invitrogen [AB1], PA5-31504; Bio-Techne [AB2], H00124404-B01P) and GAPDH (Cusabio, CSB-PA00025A0Rb; 1:500). Membranes were then incubated for 1 h at room temperature with the corresponding HRP-conjugated secondary antibodies: anti-mouse HRP (Dako, P0260) or anti-rabbit HRP (Dako, P0217). Immunoreactive bands were detected using ECL (Bio-Rad, 102031862), and chemiluminescence signals were acquired using an iBright FL1500 imaging system (Invitrogen). For GAPDH detection, membranes were stripped using Western Blot Stripping Buffer (ChemCruz), re-blocked in 5% milk in PBS-T and incubated with the corresponding primary and secondary antibodies as described above.

### Immunofluorescence analysis

PFA-fixed sperm smears were rehydrated in PBS and subjected to heat-induced antigen retrieval for 20 min in 0.01 M citrate-based antigen retrieval solution (Vector Laboratories). Slides were permeabilized for 10 min in 0.2% Triton X-100 and blocked for 1 h at room temperature in PBS containing 0.02% Triton X-100 and 1% bovine serum albumin (BSA). Primary antibodies (**Table 3**) were diluted in blocking buffer and incubated overnight at 4°C in a humidified chamber, except for the anti-SEPT4 antibody, which was incubated for 2 h at room temperature. Slides were then incubated for 1 h at room temperature with the appropriate Alexa Fluor-conjugated secondary antibodies (**Table 3**). Slides were mounted using Vectashield mounting medium containing DAPI (Vector Laboratories) and examined using a Zeiss AxioImager microscope equipped with a 63X objective. Image analysis was performed using ImageJ.

### Transmission electron microscopy

Sperm cells (10 million) were collected from fresh ejaculate, washed with M2 medium (Sigma-Aldrich), fixed and embedded in semi-thin sections as previously described^**24**^. Samples were examined using a JEOL 1011 electron microscope (JEOL Ltd.).

### Generation of the SEPT12 T68M expression construct

The FLAG-SEPT12 expression construct was provided by William S. Trimble and Carol Froese. It is based on a modified pcDNA3.0(+) vector carrying an N-terminal FLAG tag fused to human *SEPT12* isoform 2 (NP_653203.2; 358 amino acids). The vector architecture is consistent with previously described FLAG-tagged septin expression constructs^25^.

The c.203C>T substitution, resulting in the p.Thr68Met amino acid change, was introduced into the parental FLAG-SEPT12 plasmid using the Q5 Site-Directed Mutagenesis Kit (New England Biolabs, E0552S), according to the manufacturer’s instructions. Mutagenic primers were designed using the NEB Q5 primer design tool: forward, 5′-GATGGTGAACATGCTGTTCAAGT-3′; and reverse, 5′-GTGGACTTGCCCAGC-3′. The primer annealing temperature was set to 64°C. PCR amplification was performed using the Q5 Hot Start High-Fidelity DNA Polymerase supplied with the kit. Following amplification, the PCR product was subjected to the KLD (kinase-ligase-DpnI) reaction provided with the kit, according to the manufacturer’s instructions, and subsequently transformed in chemically competent Escherichia coli STBL3 cells. Transformants were selected on LB agar plates supplemented with ampicillin (100 μg/mL). Individual colonies were grown in LB medium containing ampicillin, and plasmid DNA was isolated using the Monarch Plasmid Miniprep Kit (New England Biolabs). Candidate clones were screened by restriction digestion with EcoRI and PstI, followed by agarose gel electrophoresis. Selected clones were sequenced by GENEWIZ using the CMV forward and BGH reverse primers. One clone in which the c.203C>T substitution was confirmed was selected for subsequent experiments. The FLAG-SEPT12 and FLAG-SEPT12T68M plasmids were purified by midiprep, and DNA concentrations were determined by spectrophotometry.

### Cell culture and transfection experiments

HEK293T cells (Cytion, #300192) were cultured under standard conditions in MEM-GlutaMAX supplemented with 10% fetal bovine serum (FBS), 1% MEM non-essential amino acids (NEAA) and 1% penicillin–streptomycin at 37°C, in a humidified atmosphere containing 5% CO_2_. For transient transfection, HEK293T cells were transfected with 2.5 μg of the FLAG-SEPT12 or FLAG-SEPT12T68M expression plasmids using Lipofectamine 3000 (Invitrogen, L3000015), and according to the manufacturer’s instructions. Non-transfected cells were used as a negative control. Cells were incubated for 24 h at 37°C before immunostaining.

### HEK293T immunofluorescence assay

For immunofluorescence analysis, cells were grown on coverslips in 6-well plates, prior to transfection, and then fixed with 4% paraformaldehyde for 20 min. Free aldehyde groups were quenched with 0.25% ammonium chloride for 10 min, and cells were permeabilized with 0.1% Triton X-100 for 10 min. Non-specific binding was blocked with 2% BSA for 1 h. Fixed cells were incubated overnight at 4°C with a mouse monoclonal anti-FLAG antibody (Sigma-Aldrich, F1804; 1:1,000), followed by incubation with a goat anti-mouse Alexa Fluor 488-conjugated secondary antibody (Invitrogen, A11001; 1:500) for 1 h at room temperature. Coverslips were mounted on slides using ProLong Gold mounting medium with DAPI to stain nuclei (Invitrogen, P36941). Cells were images using an Axio Observer 7 (Zeiss).

## Supporting information

Table 2 primers

Table 3 antibodies

## Data Availability

All data produced in the present study are available upon reasonable request to the authors

## DECLARATIONS

### Ethics approval and consent to participate

The study was approved by the Ile-de-France III Committee for the Protection of Persons (CPP; authorization no. SC-2748) and conducted in accordance with the Declaration of Helsinki. Written informed consent was obtained from all participants.

### Author contributions

Patient enrollment, clinical examination and phenotyping: LF, CT and ED. Exome sequencing and bioinformatic analyses: NTM and PR. Experimental work (western blotting, immunofluorescence, RT-PCR): LM and MW. Contribution to microscopy experiments: EL and SD. Cell culture experiments: SLB and MW. TEM analysis, contribution to data analysis and critical revision of the manuscript: AT. Study design, preparation of figures and writing of the manuscript: MW. All authors critically reviewed the manuscript and approved the final version.

## Acknowledgements

We thank all the patients for their participation in this study, as well as the referring physicians. We are grateful to William S. Trimble and Carol Froese for providing the SEPT12 expression plasmid. We also thank the staff of the Service de Biologie de la Reproduction at Cochin Hospital (Paris, France) for semen sample evaluation, the Electron Microscopy Facility of the Institut Cochin (PIME, Paris France), and the microscopy facility of the Institute for Advanced Biosciences (MicroCell, IAB, Grenoble France) for their support.

---

**Supplementary Figure 1. Visualization of the *SEPTIN12* variant with Integrative Genomics Viewer (IGV)**.

Position chr16:4786069 is shown at the bottom by a black arrow on the reference sequence. Above the reference sequence, pink and blue rectangles represent the forward and reverse reads, respectively, obtained from the patient’s sequencing. All the reads show the presence of the nucleotide A in place of the nucleotide G on the reference sequence. The variant (A in green) appears equally in forward and reverse reads, confirming the quality of the sequence and of the genotype. Overall, 151 reads were seqdisouenced at the selected position, with 99% indicating an A and thus the presence of a homozygous variant. Since the SEPTIN12 gene is encoded on the reverse strand, the impact on the coding sequence is c.203C>T (p.Thr68Met).

