## Supplemental Figure 1 for "Case report of a novel *SEPT12* missense variant impairing septin filament assembly and annulus formation in human asthenozoospermia"

### Slide 1
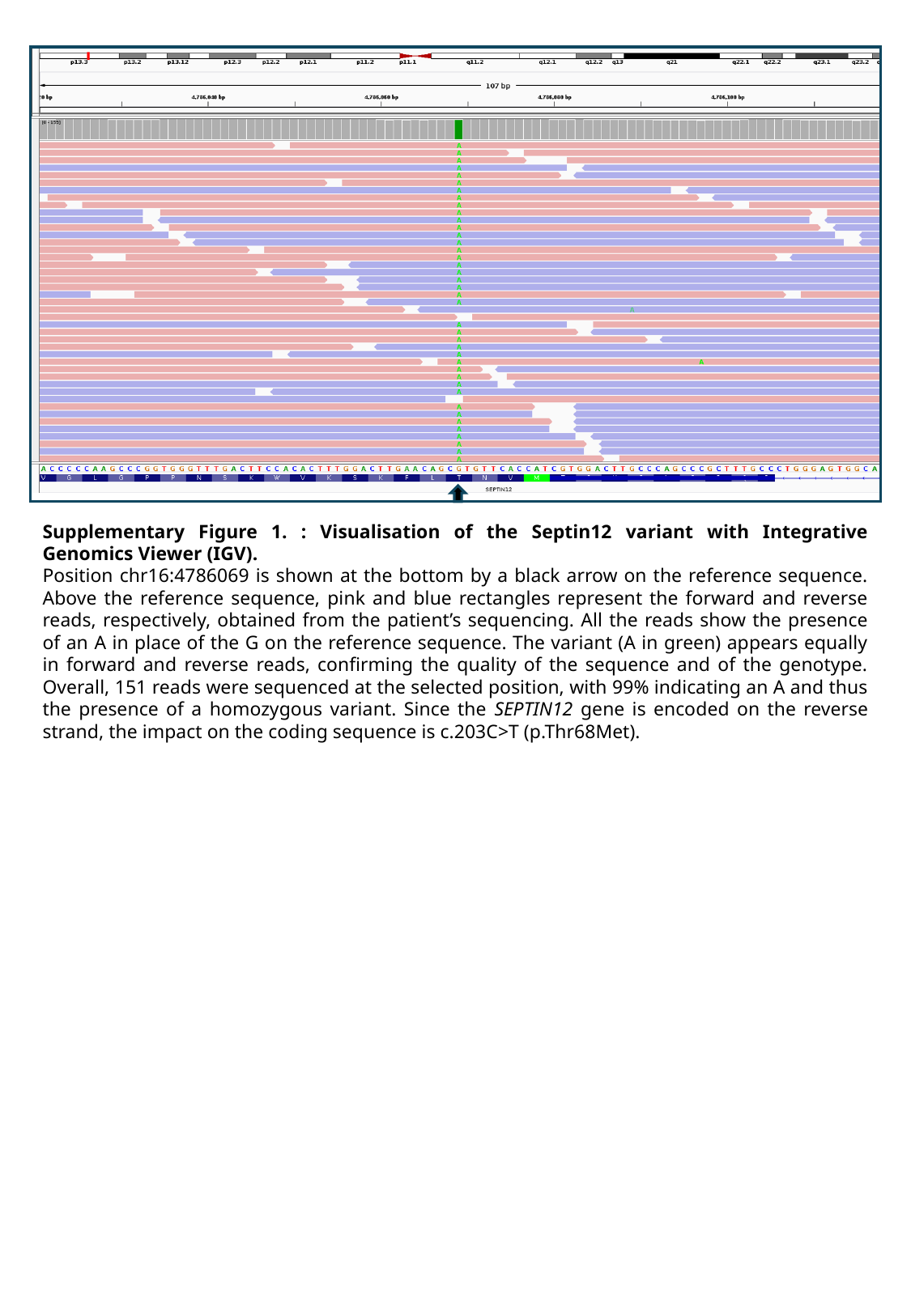

Supplementary Figure 1. : Visualisation of the Septin12 variant with Integrative Genomics Viewer (IGV).
Position chr16:4786069 is shown at the bottom by a black arrow on the reference sequence. Above the reference sequence, pink and blue rectangles represent the forward and reverse reads, respectively, obtained from the patient’s sequencing. All the reads show the presence of an A in place of the G on the reference sequence. The variant (A in green) appears equally in forward and reverse reads, confirming the quality of the sequence and of the genotype. Overall, 151 reads were sequenced at the selected position, with 99% indicating an A and thus the presence of a homozygous variant. Since the SEPTIN12 gene is encoded on the reverse strand, the impact on the coding sequence is c.203C>T (p.Thr68Met).
